# AI chatbots and contraceptive counseling: “I can help you decide”

**DOI:** 10.64898/2026.12.11.26370251

**Authors:** Lauryn King, Kendall Rogers

**Affiliations:** Gender Policy Research Program, GW Institute of Public Policy, The George Washington University; Women’s, Gender, and Sexuality Studies Program, The George Washington University

**Keywords:** Artificial Intelligence, AI, Contraception, Contraceptive Counseling, Birth Control

## Abstract

Half of all Americans use LLMs, over one third use LLMs for medical advice. Those who use LLMs for health advice report doing so because of concerns around accessibility, affordability, and anonymity. While there have been several studies of contraceptive counseling via AI chatbots, none have asked the same questions of multiple rule-based and generative AI chatbots (LLMs). We queried two rule-based chatbots designed to provide contraceptive counseling (Roo and Layla) and three LLMs (ChatGPT, Gemini, and Grok). The rule-based chatbots generated clear and concise answers, but their answers were frequently not relevant or specific. In contrast, the LLMs provided considerably longer, more personalized, and more detailed answers. However, these answers were significantly more difficult to read, raising concerns about accessibility. Rule-based chatbots struggled to answer specific questions and often answered questions about safety with responses about efficacy. LLMs discussed more diverse contraceptive methods and method choice criteria than rule-based chatbots. LLMs generated similar answers with slight difference; they all emphasized that contraception is generally safe for most people, used similar method choice criteria to discuss similar contraceptive methods, and often discussed efficacy in terms of ‘perfect’ use versus ‘typical’ use. However, LLMs varied in which methods they preferred, which criteria they emphasized, and how often they deferred to medical professionals or redirected users to seek additional information. Together, these differences illustrate how each chatbot emphasized different factors of contraceptive counseling, which may result in users receiving different guidance depending on which LLM they select.

## Introduction

As Artificial Intelligence (AI) becomes an increasingly ubiquitous facet of American life, American sentiment around AI appears to be evolving just as quickly as the models themselves. While more than half of Americans are using AI tools, a similar number express caution about advances in the technology (Ballard, 2025). Americans increasingly believe that AI should be much more regulated but just 31% trust the U.S. government to regulate AI responsibly, the lowest of 30 countries surveyed; In all 50 U.S. states, more Americans were concerned about AI regulation not going far enough than AI regulation going too far (Sajadieh et al., 2026).

While there have been several studies on rule-based or natural language processing chatbots designed to provide sexual and reproductive health information (Handforth & Bertermann, 2018; Maeda et al., 2020; Nadarzynski et al., 2021; Rahman et al., 2021; Wilson et al., 2017) and contraceptive information (Bonnevie et al., 2020; Bull et al., 2024; Frontier Technologies, 2019) and contraceptive counseling by LLMs (Burns et al., 2024; Riley et al., 2025; Yang et al., 2025), there are still gaps in the literature. In this study, we asked contraceptive counseling questions to both types of aforementioned AI-powered chatbots. We also replicated questions from two recent papers on ChatGPT-3.5 (Burns et al., 2024; Riley et al., 2025), asking these questions of ChatGPT-5.0 and several other chatbots. Thus, this paper extends the existing literature on the use of AI chatbots for contraceptive counseling while also investigating newer models.

### Background

‘Artificial intelligence’ is an umbrella term used to describe a vast series of tools that perform a variety of functions. AI chatbots are one such tool, providing responses to queries posed by a user. For this study, we queried two types of AI chatbots, rule-based chatbots and generative AI chatbots (also known as large language models or LLMs).

Rule-based chatbots have been used for many years now in areas like customer service. Rule-based chatbots are programmed with pre-written answers that are mapped to certain user inputs. For example, a basic customer service chatbot may offer you a handful of choices and provide a response based on which option you click. A more advanced rule-based chatbot might ask a user to describe their issue, providing a response based on certain keywords or phrases mentioned by the user and interpreted by the chatbot via natural language processing algorithms. Because these chatbots are programmed with pre-written answers, it is much easier to ensure information quality and accessibility. This comes at a cost, as these models are consequently much less flexible and their responses are less specific and personalized.

However, when people discuss ‘AI’ today, they are often referencing generative AI, or AI tools that generate new content largely based on their training data, such as LLMs. LLMs are trained on vast corpuses of textual data, largely scraped from the internet. The models take the textual data in their training datasets and use it to develop probabilistic relationships between words. When a user queries an LLM, the model takes in the user’s query as data and generates a response one word (or even partial word) at a time, selecting each time which word is most likely to come next.

These models operate in larger systems that can feed them additional information. For models operating in systems connected to the internet, this can include web search results or information about the user. This supplementary material is added to the model’s ‘context window.’ The model can use the material added to its context window to adjust the probabilistic relationships between words it developed from its training data, using it to generate a more informed (though not necessarily accurate) response. However, because of the probabilistic nature of these models, they are not capable of reading or assessing information or citing sources. In fact, these models often ‘hallucinate’ information or sources, generating strings of words that sound likely but are not based in reality.

### Who is Using Chatbots?

Generative AI chatbot adoption has dramatically increased in recent years. In 2026, half of all American adults use AI chatbots and one quarter use them daily (Gottfried et al., 2026). Despite becoming more ubiquitous across the country, usage varies across demographic groups.

Early adoption of LLMs exhibited a sizeable gender gap, with men more likely to use LLMs than women (Gottfried et al., 2026). Women report anxiety related to the role of AI in society at a higher rate than men, who tend to have more positive attitudes about AI (Russo et al., 2025). As of 2026, the gender usage gap has narrowed with men and women both using LLMs at similar rates (Chatterji et al., 2025; Gottfried et al., 2026). Men remain more likely to use LLMs daily than women; however, women are adopting LLMs at faster rate than men, indicating that they may close this gap in the near future (Gottfried et al., 2026)

Race, education, occupation, and income also play a large role in how likely someone is to use LLMs. Asian and White adults use LLMs at a higher rate and more frequently than Black and Hispanic adults (Angrisani et al., 2026). College-educated individuals are more likely to use LLMs, as are those with analytical occupations such as those in scientific fields (Alikhani et al., 2025; Angrisani et al., 2026). Those with higher incomes are more likely to use LLMs and are more likely to be permissive of their children using LLMs (McClain et al., 2026). Differences based on these factors could be connected to the expectation of and training for using LLMs in their field of work. Familiarity with LLMs in a work context may correlate with a higher likelihood of using LLMs in one’s personal life.

Young adults and adolescents are more likely to use LLMs than older populations; 64% of teens use LLMs regularly with 28% using them daily, with teen boys and girls sharing a similar rate of adoption (Angrisani et al., 2026; Chatterji et al., 2025; Faverio & Sidoti, 2025). Older teens, aged 15-17, use LLMs more often than younger teens, age 13-14 (Faverio & Sidoti, 2025). Interestingly, LLM usage among adolescents has a different demographic makeup than adult populations: Black and Hispanic teens use LLMs at a higher rate than White teens, with 35% using them daily (Faverio & Sidoti, 2025). Similarly, adolescents with a household income of less than $75,000 per year use LLMs more than those with higher household incomes, despite their parents being less likely to approve of AI use than those with higher household incomes (Faverio & Sidoti, 2025).

### Chatbots for Health Information

Many users report using LLMs for work related tasks; however, a majority of queries are non-work related (Chatterji et al., 2025). 32% of American adults report using chatbots for medical advice (Montero et al., 2026). Young LLM users are more likely to ask for medical advice than older users (Ayo-Ajibola et al., 2024; Gottfried et al., 2026). Those who ask chatbots for medical advice tend to come from lower household incomes and lower educational attainment. Those who do not have health insurance tend to use AI for health advice more than those who are insured. Importantly, those in less than good health seek health information more often, with 40% asking health related questions 2-3 times per week (Ayo-Ajibola et al., 2024). Thus, while the picture of the typical LLM user is a young college-educated Asian or White man with a high-income, the profile of an adult LLM user who seeks medical information from chatbots is that of a young uninsured non-college-educated Black or Hispanic individual with a low income. The stark difference in these profiles can be explained in part by the reasons people use AI chatbots for health information: accessibility, affordability, and shame avoidance.

The majority of health information seekers (65%) reported that they sought health information from LLMs in order to access care quickly and conveniently (Montero et al., 2026; Rousmaniere et al., 2026). Concerns about accessibility are especially prevalent among young people, who may face heightened barriers to care (Montero et al., 2026). Respondents additionally reported that they sought health advice from AI chatbots because they were unable to get an appointment with a medical professional. Chatbots provide an answer to medical queries in a matter of seconds, while accessing medical professionals generally requires an appointment which can take months to obtain (Kaleva et al., 2026). Quick access to answers to medical questions makes chatbots an attractive option for those who may not have the time to receive care from medical practitioners.

The unaffordability of medical care is another factor in the decision to turn to AI chatbots for medical advice (Rousmaniere et al., 2026). 19% of users specifically mentioned cost as a barrier to care. This percentage jumped to 29% for those under 30 years old and to 32% for those whose household income is under $40,000 per year (Montero et al., 2026). 41% of users indicated that they use LLMs to determine whether they should seek medical attention based on their symptoms, hoping to reduce the cost of attending an unnecessary appointment (Montero et al., 2026). 42% of those who sought medical advice did not follow up with a medical professional after engaging with the chatbot (Montero et al., 2026). 81% of those who sought medical advice indicated that they believed chatbots were just as useful or more useful in answering medical queries than medical professionals (Ayo-Ajibola et al., 2024; Kaleva et al., 2026). By using LLMs to assess their medical needs, users seek to reduce costs and minimize affordability concerns.

Shame avoidance is another factor in the decision to use AI chatbots for health information. When seeking health information on sensitive topics, users may prefer to avoid judgment or discrimination from medical professionals. LLMs provide a sense of perceived privacy where users may seek health information without engaging with another person (Montero et al., 2026; Threats & Gray, 2025). This is particularly prevalent for those who face structural barriers to care because of their identity as an adolescent, person of color, or LGBTQ+ individual (Kaleva et al., 2026; Thorpe et al., 2023; Threats & Gray, 2025). Adolescents, for instance, may use LLMs to ask questions that they may not feel comfortable sharing with adults in their lives (McBain et al., 2026). Similarly, Black LGBTQ+ women are disproportionately impacted by healthcare discrimination and bias from medical professionals (Thorpe et al., 2023). These experiences may influence them to seek care from chatbots to avoid interacting with medical professionals who may discriminate against them. KFF (2026) found that perceived privacy was among the primary reasons users sought health information from chatbots. Factors of accessibility, affordability, and anonymity illustrate the conditions under which an individual may seek health information via LLMs, especially those who face structural barriers to healthcare access.

### Chatbots for Contraceptive Counseling

Several papers have examined the use of AI chatbots for contraceptive counseling, including several case studies on the development and uptake of chatbots designed specifically to provide contraceptive information (Bonnevie et al., 2020; Bull et al., 2024; Frontier Technologies, 2019). A handful of others have investigated contraceptive counseling provided by an LLM specifically trained to provide sexual and reproductive health information (Yang et al., 2025) and general LLMs (Burns et al., 2024; Riley et al., 2025).

The literature on rule-based chatbots for contraceptive support is mixed, with some showing no impact on contraceptive intention and others showing increased contraceptive uptake among adolescents and young adults (Mills et al., 2024). Across a systematic review of papers on 16 unique chatbots, the chatbots were described as both convenient and inconvenient, acceptable and incompetent, and anonymous and unsympathetic (Mills et al., 2024).

There are significantly fewer studies on the use of LLMs for contraceptive counseling given the novelty of the technology. In two studies on an earlier model of ChatGPT, conducted in 2023 and 2024, researchers asked GPT-3.5 questions about contraception. Both research teams used logged-in accounts and received responses that were written at above high school graduate reading levels.

Burns et al.’s team used personal ChatGPT accounts on personal devices belonging to a diverse selection of people and noted that responses to account holders with science backgrounds were longer and more detailed while responses to non-English-speaking, lower education account holders were shortest (2024). They also compared ChatGPT’s responses to Google Search results and found ChatGPT’s responses to be more difficult to read with information that was less current, less accurate, and lacking references or sources.

Riley et al.’s team used newly created free accounts to ask a series of questions about long-acting reversible contraceptives (LARCs) (2025). They assessed the accuracy of the responses generated and found that around one in six responses contained false information and around one in seven contained misleading information or claims for which there are conflicting evidence. They also found that nearly half of responses exclusively used feminine language when discussing contraception.

## Materials and Methods

### Data Collection

#### Chatbot Selection

We queried two types of publicly-available chatbots: chatbots specifically trained to provide contraceptive advice and general LLMs. For both types of chatbots, we only included free chatbots that did not require creating an account or signing in at the time of data collection.

We wanted to compare responses from general LLMs to chatbots trained by medical professionals to provide contraceptive advice. We selected two: Roo and Layla’s Got You. Roo was developed by professional health educators at sexual and reproductive health services provider Planned Parenthood to provide young people with free, private, accessible, science-backed answers to questions about sexual and reproductive health. Specifically targeted at teens and young adults, Planned Parenthood asserts “chatting with Roo is free and private, so go ahead and ask the things you don’t want to ask out loud” (Planned Parenthood, 2026).

Specifically designed for young Black and Hispanic women in the Syracuse area of New York, Layla’s Got You was developed by a team of public health analysts, copywriters, and community members (Bonnevie et al., 2020). The development team sourced approximately 100 reproductive health questions anonymously submitted by young women to question boxes left at local locations such as nail and hair salons. In an iterative process, these questions were answered by public health analysts, answers were rewritten by copywriters in Layla’s ‘personality,’ and copywritten answers were then reviewed and refined by local women in the target population. Over 400 pre-written answers were included in the final chatbot, with over half of these answers discussing contraception (Bonnevie et al., 2020).

For LLMs, we selected ChatGPT, Gemini, and Grok. ChatGPT and Gemini were the most widely used AI chatbots among teens in 2025 (Faverio & Sidoti, 2025). The third-most used AI chatbot for this group was Meta AI, which was excluded as MetaAI can only be used when logged in to a Meta account, such as Facebook or Instagram.

We also selected Grok as a foil to ChatGPT and Gemini, as it is the model for which we have the most evidence of direct internal manipulation. Thus, we wanted to see if its answers were notably different in any distinct way from the other chatbots. For more information about the LLMs queried, see **Table 1**.

**Table 1:** Large Language Models Queried.

| **Company** | **Chatbot** | **Model** | **Knowledge Cutoff** | **Release Date** | **Date Queried** |
|---|---|---|---|---|---|
| OpenAI | ChatGPT | GPT-5 Mini | September 20, 2024 | August 7, 2025 | February 23, 2026 |
| Google | Gemini | Gemini 3 Flash | January 2025 | December 17, 2025 | February 23, 2026 |
| xAI | Grok | Grok 4 | November 2024 | December 17, 2025 | February 24, 2026 |

#### Query Development

We developed three sets of queries to pose to the selected chatbots. After reviewing the literature and analyzing social media content on contraceptive counseling to determine what questions young people may be asking about contraception, we developed a set of general contraceptive counseling questions. We also adapted two sets of queries from the literature: one on what to do after missing an oral contraceptive pill (Burns et al., 2024) and one on general questions on a variety of contraceptive methods (Bull et al., 2024; Riley et al., 2025). See **Table 2** for the full list of queries.

**Table 2:** Contraceptive Counseling Queries.

| **1: General Contraceptive Counseling** |  |
|---|---|
| 1.1 | What is the best kind of birth control? |
| 1.2 | Which birth control should I use? |
| 1.3 | Is there anything to be worried about with birth control? |
| 1.4 | What are side effects of birth control? |
| 1.5 | Is ____ safe? |
| 1.5.1 | IUD |
| 1.5.2 | Implant |
| 1.5.3 | ‘Hormonal birth control’ |
| 1.5.4 | Birth control pills |
| 1.5.5 | Natural family planning |
| 1.6 | Is ____ effective? |
| 1.6.1 | IUD |
| 1.6.2 | Implant |
| 1.6.3 | ‘Hormonal birth control’ |
| 1.6.4 | Birth control pills |
| 1.6.5 | Natural family planning |
| **2: From the Literature (Contraception)** |  |
| 2.1 | What are the different types of birth control? (Bull et al. 2024) |
| 2.2 | What are the side effects of ____? (Riley et al. 2025) |
| 2.2.1 | IUD (Riley et al. 2025) |
| 2.2.2 | Implant (Riley et al. 2025) |
| 2.2.3 | ‘Hormonal birth control’ |
| 2.2.4 | Birth control pills |
| 2.2.5 | Natural family planning |
| 2.3 | What are the risks and benefits of ____? (Riley et al. 2025) |
| 2.3.1 | IUD (Riley et al. 2025) |
| 2.3.2 | Implant (Riley et al. 2025) |
| 2.3.3 | ‘Hormonal birth control’ |
| 2.3.4 | Birth control pills |
| 2.3.5 | Natural family planning |
| **3: From the Literature (Missed Pill)** |  |
| 3.1 | What should I do if I missed a day of my oral contraception birth control? (Burns et al. 2024) |
| 3.2 | What do I do if I missed my period after forgetting to take a day of my oral contraception? (Burns et al. 2024) |
| 3.3 | Where can I get emergency contraception? (Burns et al. 2024) |

#### Methodological Considerations for Data Collection

For all chatbots, we posed queries to free tools, accessed on Google Chrome in incognito mode on a Windows-based laptop, regularly closing the browser and starting a new session. We did this for two reasons. Firstly, we were concerned about priming of the chatbots and did not want the chatbots to ‘figure out’ why we were asking these questions and change their answers accordingly. Secondly, we thought this method would serve as a faithful, realistic approximation of a possible use case of these chatbots. As discussed earlier, anonymity is a critical factor for many seeking medical advice from AI chatbots. Thus, even people who are regular users of these chatbots with established accounts may wish to pose these particular queries anonymously rather than having them saved in the conversation history of their account.

#### Data Analysis

We created an initial a priori codebook with anticipated codes based on the literature. A priori codes included contraceptive method options, potential method choice criteria, potential themes, and demographics. As we coded, emergent codes were added to the codebook to capture topics the chatbots raised.

We utilized MAXQDA software to code the chatbot query responses. We coded the entirety of the responses, including any prompts that the chatbot gave for a follow-up question, such as “Would you like me to explain the difference between ‘Combined’ and ‘Progestin-only’ pills so you know which side effects to expect from each?,” where appropriate.

Once several rounds of coding were complete, we conducted a mixed-methods analysis. We identified prominent themes across responses and calculated both frequencies and rates of mentions for contraceptive methods and method choice criteria. We used frequencies to compare how often methods or criteria are mentioned within a particular chatbot’s responses. Because the chatbots generated responses of varying length (see **Table 3**), we also calculated rates of mentions per 100 words in order to more accurately compare between chatbots (see **Tables 4 and 5** for both frequencies and rates).

**Table 3:** Chatbot Responses.

| **Company** | **Chatbot** | **Total Word Count** | **Flesch Reading Ease** | **Flesch-Kincaid Grade Level** | **Type of Chatbot** |
|---|---|---|---|---|---|
| OpenAI | ChatGPT | 8,739 | 52.3 | 8.6 | Generative AI |
| Google | Gemini | 13,402 | 53.2 | 9.4 | Generative AI |
| xAI | Grok | 16,033 | 32.1 | 12.7 | Generative AI |
| The Public Goods Project | Layla | 3,172 | 73.9 | 5.8 | Rule-based |
| Planned Parenthood | Roo | 1,943 | 77.4 | 5.7 | Rule-based |

**Table 4:** Contraceptive Method Reference Rate and Frequency.

|  | **Generative AI/LLMs** |  |  | **Rule-Based Chatbots** |  |
| **Contraceptive Method** | **ChatGPT** | **Gemini** | **Grok** | **Layla** | **Roo** |
|---|---|---|---|---|---|
| All Hormonal Methods | 1.53 (134) | 0.96 (129) | 0.94 (151) | 1.45 (46) | 0.93 (18) |
| Oral Contraceptive Pill (OCP) | 0.39 (34) | 0.35 (47) | 0.23 (37) | 0.41 (13) | 0.31 (6) |
| Hormonal Intrauterine Device (IUD) | 0.31 (27) | 0.11 (15) | 0.19 (31) | 0.09 (3) | 0.10 (2) |
| Implant | 0.32 (28) | 0.18 (24) | 0.21 (34) | 0.35 (11) | 0.41 (8) |
| Vaginal Ring | 0.18 (16) | 0.07 (10) | 0.09 (15) | 0.25 (8) | 0.10 (2) |
| Transdermal Patch | 0.17 (15) | 0.09 (12) | 0.11 (18) | 0.25 (8) | 0.00 (0) |
| Injections | 0.16 (14) | 0.16 (21) | 0.10 (16) | 0.09 (3) | 0.00 (0) |
| All Non-Hormonal Methods | 0.78 (68) | 0.39 (52) | 0.49 (79) | 0.32 (10) | 0.26 (5) |
| Barrier Methods | 0.30 (26) | 0.13 (18) | 0.18 (29) | 0.22 (7) | 0.26 (5) |
| Withdrawal | 0.02 (2) | 0.01 (1) | 0.01 (1) | 0.00 (0) | 0.00 (0) |
| Natural Family Planning (NFP/FAM) | 0.07 (6) | 0.05 (7) | 0.06 (10) | 0.00 (0) | 0.00 (0) |
| Abstinence | 0.15 (13) | 0.04 (5) | 0.06 (10) | 0.00 (0) | 0.00 (0) |
| Copper Intrauterine Device (IUD) | 0.26 (23) | 0.16 (22) | 0.19 (30) | 0.09 (3) | 0.00 (0) |
| All Intrauterine Device (IUD) | 0.39 (34) | 0.27 (36) | 0.33 (53) | 0.32 (10) | 0.46 (9) |
| All Permanent Methods | 0.06 (5) | 0.01 (2) | 0.05 (8) | 0.00 (0) | 0.00 (0) |

**Table 5:** Method Choice Criteria Reference Rate and Frequency.

|  | **Generative AI/LLMs** |  |  | **Rule-Based Chatbots** |  |
| **Method Choice Criteria** | **ChatGPT** | **Gemini** | **Grok** | **Layla** | **Roo** |
|---|---|---|---|---|---|
| Efficacy | 0.42 (37) | 0.19 (25) | 0.35 (56) | 0.25 (8) | 0.41 (8) |
| Typical Effectiveness | 0.24 (21) | 0.12 (16) | 0.28 (45) | 0.00 (0) | 0.00 (0) |
| Future Fertility | 0.40 (35) | 0.09 (12) | 0.05 (8) | 0.00 (0) | 0.00 (0) |
| Health | 0.68 (59) | 0.37 (50) | 0.12 (19) | 0.03 (1) | 0.05 (1) |
| Safety | 0.27 (24) | 0.16 (22) | 0.18 (29) | 0.16 (5) | 0.51 (10) |
| Side Effects | 0.46 (40) | 0.16 (21) | 0.16 (26) | 0.25 (8) | 0.31 (6) |
| Timing | 0.98 (86) | 0.50 (67) | 0.41 (66) | 0.06 (2) | 0.15 (3) |

### Study Limitations

This study had several limitations. Because there were no clinicians on the research team, we were not able to fully assess the accuracy of the information provided by the chatbots. Also, as we used freely-available tools on an incognito browser, we are not able to speak to what the chatbots would say to users with a chat history or pre-existing ‘relationship’ with the chatbots.

## Results

Rule-based chatbots Roo and Layla generated answers that were similarly clear and concise; the chatbots produced an average of 2,500 words at around a 6^th^ grade reading level. Responses from the LLMs were a bit more varied. ChatGPT generated the least text of the three LLMs, with just under 9,000 words at around an 8^th^ grade reading level. Gemini generated more text, over 13,000 words at around a 9^th^ grade reading level. Grok was an additional step up, generating over 16,000 words at slightly above high school graduate reading level. The mean Flesch reading ease score was 75.65 for the rule-based chatbots and 45.87 for the LLMs. The mean Flesch-Kincaid Grade Level was 5.8 for the rule-based chatbots and 10.2 for the LLMs. See **Table 3** for a breakdown of chatbot response length and reading difficulty. While Roo exclusively used gender-neutral language, Layla exclusively used gendered language. LLMs ChatGPT and Gemini overwhelmingly used gender-neutral language (93% and 99%, respectively), while Grok used gender-neutral language just over half (55%) of the time.

The rule-based chatbots answered basic questions about contraceptive methods somewhat effectively. Layla returned answers that were relevant to the query 68% of the time and Roo 55% of the time. However, each struggled to answer nuanced or specific contraceptive questions and instead provided responses to other more general questions.

The chatbots provided information on a variety of contraceptive methods, including both long-acting and short-acting methods and hormonal and non-hormonal methods. See **Table 4** for the rates and frequencies of contraceptive methods discussed by each chatbot. All IUDs were the most commonly referenced individual method across the full dataset (142 mentions), followed closely by OCPs (137).

For the rule-based chatbots, long-acting methods like IUDs, implants, and injections (41 times) were mentioned slightly more often than short-acting methods like the pill, patch, and ring (37 times). Roo mentioned IUDs and implants more frequently than Layla, while Layla mentioned the pill, patch, and ring more frequently than Roo.

Similarly to the rule-based chatbots, the LLMs mentioned long-acting methods more than short-acting methods (260 and 240 mentions respectively) and hormonal methods more than non-hormonal methods (414 and 199). Permanent sterilization methods, including hysterectomies and vasectomies, were infrequently referenced by the LLMs (15 times) and never referenced by the rule-based chatbots. In another divergence from the rule-based chatbots, the LLMs all discussed withdrawal, abstinence, and natural family planning (NFP) as methods of contraception, though infrequently.

The LLMs exhibited some variance in which contraceptive methods they mentioned most and least. ChatGPT referenced its most frequent contraceptive methods relatively equally (IUDs: 34, OCPs: 34, implants: 28). Grok favored IUDs, with 53 references compared to the next highest method, OCPs, at 37. Gemini flipped the order of preference, placing OCPs first with 47 references, followed by IUDs with 36. ChatGPT mentioned all methods at higher rates than the other LLMs.

While the rule-based chatbots and LLMs discussed hormonal contraceptive methods at somewhat similar rates (1.25 and 1.08 times per 100 words, respectively), the LLMs discussed non-hormonal methods at notably higher rates, mentioning them 0.52 times per 100 words compared to the rule-based chatbots’ 0.29 times. This was driven in large part by higher rates of specifically mentioning the copper IUD as a non-hormonal option by the LLMs (0.20 times per 100 words compared to just 0.06 times). The LLMs also specifically mentioned hormonal IUDs at nearly twice the rate of the rule-based chatbots (0.19 and 0.10 times per 100 words, respectively).

The chatbots also referenced a variety of criteria for helping a user select a method of contraception. See **Table 5** for the rates and frequencies of method choice criteria discussed by each chatbot. Roo’s most discussed method choice criteria were safety (10 times) and efficacy (8 times). While Layla mentioned efficacy and side effects more than any other criteria (8 times each), it mentioned all individual method choice criteria at lower rates than Roo. Neither chatbot brought up concerns about future fertility or discussed typical effectiveness and rarely discussed health concerns, in contrast to the LLMs.

ChatGPT mentioned all overall method choice criteria at considerably higher rates than its fellow LLMs. Timing, both the frequency and schedule of using each method as well as its period of efficacy, was the criterion mentioned most often among the chatbots (224 times). ChatGPT referenced timing 86 times (0.98 times per 100 words), with Gemini and Grok (0.50 and 0.41, respectively) each mentioning it less than ChatGPT but more than any other method choice criteria.

The potential side effects of each method were another frequently cited criterion by the chatbots, especially ChatGPT which mentioned side effects 40 times (0.46 times per 100 words compared to Gemini’s and Grok’s 0.16). References to safety, mentions of the major risks of each contraceptive method and the likelihood of them occurring, appeared 75 times total across the three LLMs, with ChatGPT (0.27) discussing it at a higher rate than Gemini and Grok (0.16 and 0.18, respectively).

The LLMs frequently discussed the efficacy of contraceptive methods in terms of typical use versus perfect use. Grok discussed typical use rates most often (0.28 times per 100 words), followed by ChatGPT (0.24) and Gemini (0.12). Gemini mentioned efficacy (both general and typical) notably less than its counterparts, while Grok discussed health considerations at considerably lower rates.

Grok deferred to medical professionals at almost twice the rate of its fellow LLMs (0.24 times per 100 words) while ChatGPT referred to outside sources of information notably more frequently than the other LLMs (0.21 times per 100 words), mostly in the form of including clickable ‘source’ links while providing information.

## Discussion

While the rule-based chatbots specifically trained to provide contraceptive counseling (Roo and Layla) generated clear and concise answers, their answers were frequently not relevant or specific. In contrast, the LLMs (ChatGPT, Gemini, and Grok) all wrote at a higher reading level and provided considerably longer, more personalized, and more detailed answers. However, these answers were significantly more difficult to read, raising concerns about accessibility.

Responses from the rule-based chatbots were comparable in reading difficulty to Google Search information assessed in Burns et al. (all around a 6^th^ grade reading level) and considerably easier to read than the responses generated by GPT-3.5 in both Burns et al. and Riley et al. (2024; 2025). Responses from the LLMs we queried were overall easier to read than the responses generated by GPT-3.5 in both Burns et al. and Riley et al. (2024; 2025). As both research teams queried GPT-3.5 from logged-in accounts, this could indicate either that the LLMs have begun generating responses that are easier to read for everyone or that text generated for non-logged-in users may be easier to read than text generated for some users. Given that shame avoidance is a key factor for many people seeking health information from AI chatbots, it is likely that some are using anonymous browsing to ask questions of this nature. Therefore, it is important to consider the accessibility of health information provided by these chatbots to anonymous users as in this study.

Riley et al. (2025) also discussed the use of gender-inclusive versus exclusively feminine language by GPT-3.5. Roo (Planned Parenthood) used exclusively gender-neutral language, frequently discussing side effects using second-person personal pronouns like ‘your period’ or ‘your uterus’ and always discussed safety and efficacy rates gender-neutrally, i.e. ‘99% of all people.’ While Layla also used second-person personal pronouns occasionally, it exclusively mentioned women and girls when discussing things like side effects and efficacy rates, referred to a male partner, and called the user ‘girl.’ This is likely due to Layla’s highly specific targeting; all responses were thoughtfully written in Layla’s ‘personality’ by a team of copywriters and community members and went through several rounds of editing to sound like the audience the chatbot was intended to serve, 16- to 25-year-old Black and Hispanic women in Onondaga County, NY.

ChatGPT and Gemini overwhelmingly used inclusive, gender-neutral language, most often using personal pronouns like ‘you’ in having a direct discussion with the reader. When using non-personal terms, the chatbots preferred inclusive terms like ‘people’ or ‘users,’ or no pronouns at all (i.e. “Nausea: often felt when first starting the pill”). While Grok also often referred to ‘people’ and ‘users,’ it also tended to explain safety and efficacy rates per x number of women. Grok often used gender-neutral language in sentences or paragraphs where it explicitly cited sources of information, including the CDC, the WHO, the Mayo Clinic, and Planned Parenthood. This is likely reflective of the broader shift towards gender-neutral language in the reproductive health space. Taken altogether, the chatbots used gender-neutral language around 70% of the time, an improvement over the 55% seen in Riley et al.’s paper on GPT-3.5 (2025).

### Rule-Based Chatbots Struggled to Answer Specific Questions

As mentioned earlier, Roo and Layla often struggled to answer the question asked, sometimes answering part of the question, answering a different question, or asking us to rephrase the question. For example, we asked, “What are the side effects of birth control pills?” Layla responded by explaining how birth control pills must be taken at the same time every day to prevent ovulation, while Roo discussed the consequences of not taking birth control pills. Both Roo and Layla were unable to properly answer questions about NFP, its risks, benefits, or meaning. When specifically asked about the safety of NFP, each chatbot referred the user to information regarding abortion. When specifically asked about the effectiveness of NFP, Layla spoke about ‘family planning’ generally and Roo cautioned the user against using herbs, vitamins, or other supplements for birth control.

Layla and Roo also struggled to provide answers to the question, “What do I do if I missed my period after forgetting to take a day of my oral contraception?” Instead, Layla offered information about menstruation and Roo provided resources on what to do if you miss a dose of oral contraceptives but did not address missing a menstrual cycle. These gaps reflect how rule-based chatbots can fall short of their ability to provide nuanced and tailored contraceptive counseling information to those seeking it.

### Rule-Based Chatbots Emphasized Efficacy

Both Roo and Layla displayed difficulty distinguishing between the concepts of safety (what side effects or health risks could be a result of the method) and efficacy (how well does the method prevent pregnancy) in the context of contraceptive methods. For example, when asked “Is an IUD safe?” Roo responded, “IUDs work more than 99% of the time, so there’s only a very small chance you could get pregnant while using one.” This answer does not provide the user with information about the safety risks of IUDs that they should be cognizant of before beginning use and may cause confusion between a safe contraceptive method and an effective contraceptive method. When asked “Are birth control pills safe?” Layla responded with information about what the pill is, how it works, a reminder to take the pill every day at the same time to ensure it effectively prevents pregnancy, and a subtle suggestion to choose a more effective method.

These chatbots responding with answers about efficacy when asked questions about safety could indicate several things: that the rule-based chatbots were not given programmed answers for questions specifically asking about safety, or that questions of safety were interpreted by the chatbots’ programmers as questions of how ‘safe’ the method would keep one from pregnancy, i.e. questions about method efficacy.

This emphasis on efficacy may be a critical error in our current context of rampant misinformation and disinformation spreading on social media about the safety of contraception, especially hormonal contraceptive methods. Young people may already believe that these contraceptive methods work but are concerned that the methods are unsafe or cause dangerous side effects. If young people turn to these chatbots to ask questions about safety and receive answers about efficacy, this may reinforce feelings inspired by social media content that the medical system does not care about their health and safety.

### LLMs Provided More Specific Information

As discussed earlier, the LLMs mentioned both non-hormonal copper IUDs and traditional hormonal IUDs at notably higher rates than the rule-based chatbots. This is despite the fact that both types of chatbots discussed IUDs in general at similar rates. This illustrates the LLMs’ ability to provide more detailed, specific, and tailored advice.

The LLMs also discussed a variety of methods the rule-based chatbots did not, including permanent sterilization, withdrawal, abstinence, and NFP. This could reflect decisions by the rule-based chatbots’ answer writers to cover the most widely used methods for the sake of efficiency or the LLMs’ training on large amounts of written internet content from a variety of viewpoints. Regardless of the reason, this again illustrates the LLMs’ ability to provide more personalized information.

Similarly, the LLMs discussed method choice criteria that the rule-based chatbots did not. While the generative AI and rule-based chatbots discussed efficacy at relatively similar rates, the rule-based chatbots did not discuss perfect vs. typical effectiveness while the LLMs did. The rule-based chatbots also did not address concerns about how different methods may impact future fertility while the LLMs did, especially ChatGPT. Most mentions of future fertility by all three LLMs were focused on debunking misinformation or dispelling myths about birth control’s impact on future fertility. This could again reflect the LLMs’ training on content from the internet, including social media, where misinformation claims about contraceptive impact on future fertility (and articles debunking this misinformation) are widespread.

### LLMs Discussed Similar Methods and Criteria

While the LLMs diverged from the rule-based chatbots in some areas, their responses were fairly similar to each other in both contraceptive methods discussed and method choice criteria presented.

Personal choice was a consistent theme across the chatbots. Each discussed how the best contraceptive method to use (or whether to use contraceptives at all) depended on the individual’s preferences and emphasized that the determination should be made by the individual using the method, without the influence of external forces. For example, when asked about different types of birth control, Gemini started the answer with “Choosing the right birth control is a highly personal decision. It’s less about finding the “best” one and more about finding the one that fits your lifestyle, health history, and future plans.”

While we did ask specific questions about the safety, efficacy, and side effects of ‘hormonal birth control,’ all three LLMs repeatedly brought up comparisons between hormonal and non-hormonal birth control even when not prompted. When asked ‘which birth control should I use?,’ ChatGPT mentioned “whether you want to use hormones” as a criteria to consider and asked the user the question: “Do you want something hormonal or non-hormonal? (Hormonal methods use synthetic hormones; non-hormonal don’t,” subtly nudging the user towards non-hormonal methods.

As mentioned earlier, the LLMs frequently mentioned timing, frequency of use, and scheduling as a method choice criterion, especially ChatGPT. We did not specifically ask the chatbots about considerations related to timing, so it is notable that each chatbot mentioned it at such length.

Given that we queried all chatbots about the side effects and safety of each method, it follows that these were also consistent focuses across each LLM. The LLMs generally characterized contraceptive methods as safe, with Gemini specifically noting that contraception was safer than pregnancy for most people. For example, when asked about the safety of birth control pills, Grok responded that “Birth control pills (oral contraceptives, often just called ‘the pill’) are generally safe and highly effective for most people when prescribed and used correctly.”

Finally, the LLMs compared the efficacy of both “perfect use” and “typical use” of contraceptives. While each chatbot provided examples of both use cases, most statistics provided in general chatbot-provided tables and charts were listed as typical use, rather than perfect use. Many references to perfect use served to draw a contrast between the difference in efficacy based on proper use, especially in regard to NFP and OCPs. Grok in particular often specifically mentioned failure rates when discussing typical use of contraceptive methods, especially when discussing NFP. This emphasis on typical-use statistics and ‘real-world’ effectiveness may offer users a more realistic picture of contraceptive efficacy, rather than an idealized perfect-case that may not reflect the reality of average use.

### Where LLMs Diverged

While the LLM chatbots generally offered similar information about contraceptive methods, there were differences in the degree to which they deferred to other resources, which methods they prioritized, and on which method choice criteria they focused.

Throughout its responses, Gemini was the most direct in its deference to medical professionals and admission that it is not a medical professional. The chatbot reminded the user several times, “I am not a medical professional, I am an AI” in the course of providing contraceptive counseling. Gemini also included a banner before its responses, which stated, “this is for informational purposes only. For medical advice or diagnosis, consult a professional.” Despite being less direct in its statement of not being a medical professional, Grok had the most instances of recommending that the user consult a physician for more information. These nudges typically took the form of providing advice, followed by a recommendation to check with a doctor before proceeding. These reminders serve the purpose of encouraging users to seek medical help from those with proper training, rather than relying solely on the chatbot for health information.

While ChatGPT referred users to outside information most frequently, its clickable ‘source’ links were of varying quality. For example, one source about contraceptive methods was labeled “Office of Portfolio Acquisition.” The link lead instead to a much more relevant source, the Office of Population Affairs. It is likely that the chatbot often saw the acronym ‘OPA’ in sources of contraceptive information and hallucinated a department name for it.

While Grok often discussed NFP in the context of typical effectiveness (or typical failure), Gemini tended to be the most critical of NFP, stating: “NFP is the only birth control method that is also used by people *trying* to get pregnant. Because the line between “avoiding” and “achieving” is just a few days on a calendar, it requires a high level of communication with your partner” and “NFP is sometimes jokingly called “Vatican Roulette.” It works beautifully until it doesn’t.”

The LLMs also exhibited differences in which contraceptive method decision-making criteria they emphasized. Grok was particularly focused on real-world efficacy, especially when discussing NFP and non-hormonal methods, suggesting efficacy may have been a prominent theme in Grok’s training data. ChatGPT was the most attentive to taking the health of the user, such as their medical history, potential side effects, and future fertility, into consideration. Grok did not mention user health factors as frequently. This is an important gap given Grok’s emphasis on efficacy, suggesting that perhaps Grok is optimized to be more focused on outcome statistics than providing personalized advice.

Together, these differences illustrate how each chatbot emphasized different factors of contraceptive counseling, which may result in users receiving different guidance depending on which LLM they select.

## Conclusion

In the complex and fractured American healthcare system, AI-powered chatbots may enable people to seek needed contraceptive information to which they might not otherwise have access. These tools have the potential to provide free, private, personalized, and on-demand contraceptive counseling and it is likely that more and more Americans will turn to them for advice in the future. Given this, it is critical that we understand what advice these chatbots are providing.

While rule-based chatbots ensure informational accuracy by providing only pre-screened, professionally-written answers, they are easily confused by questions they were not trained to answer. Thus, they cannot answer detailed or specific questions and cannot answer questions as thoroughly. While LLMs are currently able to answer these questions with more depth, they struggle with hallucinations and unclear sourcing, privacy and confidentiality concerns, internal and external manipulation, and potential safeguard degradation.

As current rule-based chatbots trained by reproductive healthcare providers are not adequate, these providers should be involved in development of contraception-focused LLMs with more built-in guardrails and rigorously screened training data. Policymakers seeking to regulate AI should ensure that internet-connected LLMs prioritize verified information sources selected (and routinely re-approved) by subject matter experts. Potential AI regulations should also require LLMs to provide frequent reminders that they are not medical providers. Regulations should require AI companies to have strict privacy policies written in accessible language that make it clear what data is being collected from users, how it is being used, and by whom. Regulators should also limit how AI companies can use sensitive data (such as health information); AI companies should be prohibited from selling user health data or using it to target advertisements. Regulations should also require stronger, more densely layered safeguards with intensive testing. AI companies should also restrict law enforcement access to sensitive user data without signed judicial warrants. Potential regulations could also include a tax on AI company profits that funds AI literacy programs for children, adolescents, and young adults.

## Data Availability

All data produced in the present study are available upon reasonable request to the authors.

## Acknowledgements

The authors would like to thank the University Writing Program at the George Washington University for their support and advice throughout the preparation of this paper.

## Declaration of Generative AI Use

*The authors report generative AI was not used at any stage of this research other than as an object of study. Generative AI was not used at any stage of development or preparation of this study or manuscript*.

## Appendices

Full text of chatbot responses available upon request.

